# Structured address data infrastructure for auditable address linkage and geocoding in biomedical informatics

**DOI:** 10.64898/2026.12.16.26370650

**Authors:** Carson S. Hartlage, Erika Rasnick Manning, Cole Brokamp

## Abstract

**Background:** Geocoding residential addresses underpins exposure assessment in health research, but most tools provide little transparency into how addresses are parsed and matched. We aimed to describe addr as reusable address-data infrastructure for reproducible health research and precise exposure assessment, and to evaluate geocoding completion, spatial-assignment agreement, coordinate separation, and computational performance in applied benchmarks.

**Methods:** We represented U.S. numbered thoroughfare addresses as typed address-number, street, and place components; implemented staged ZIP-code, street, and address-number matching; and supported local address-point linkage and TIGER street-range geocoding. We used Regrid parcel addresses and Cincinnati Children’s electronic health record (EHR) addresses for applied evaluations of accuracy, agreement, and compute timing in comparison to open street-range geocoder DeGAUSS.

**Results:** Among 439,541 Regrid addresses, addr and DeGAUSS geocoded 93.7% and 96.0% with range or range variant precision. Among 406,423 shared matches, addr had higher tract agreement (99.4% versus 98.9%) and block-group agreement (99.1% versus 97.8%) with Regrid and smaller median coordinate separation (44 versus 47 m). In the EHR comparison, stricter addr presets had higher geographic agreement with DeGAUSS, while loose settings increased geocoding completion. Strict and exact-zip were fastest in both timing samples; at 16 cores, 100,000 records required approximately 15 minutes versus 33 minutes for DeGAUSS.

**Conclusions:** addr makes intermediate address-processing decisions inspectable and reusable, supporting transparent, local, and reproducible address linkage and geocoding for privacy-sensitive health research.

## Background

### Overview

Residential addresses are core data elements in biomedical informatics, epidemiology, public health, and exposure science. They are routinely used to link health records and research cohorts to environmental, social, and built-environment characteristics (1–4). In many health datasets, however, addresses are stored as inconsistent, unstructured text strings. A single field may combine an address number, street direction, street name, street type, city, state, ZIP code, and subaddress information (e.g., apartment unit number). Extracting and normalizing these components from free-form address strings is a distinct computational task (5,6), and the same location may be recorded with misspellings, obsolete street names, missing ZIP codes, nonstandard abbreviations, inconsistent punctuation, or variable local or institutional conventions.

Address processing is often framed as a single geocoding step: a raw string is submitted to a service, and a coordinate with an optional score or status code is returned. This framing is operationally useful, but it hides important upstream decisions. Although address standardization and scored matching date back to 1960s U.S. Census Bureau systems (7), underlying operations such as parsing, normalization, street-name comparison, candidate ranking, ZIP-code relaxation, address-number matching, and fallback behavior often occur inside a geocoding system without being represented in the analytic dataset. Investigators may therefore be unable to determine whether a coordinate reflects an address-point match, a street-range interpolation, or a lower-resolution fallback. Moreover, the same address may yield different coordinates depending on the geocoding system, reference data, and matching algorithm used.

When address-processing decisions are hidden, reproducibility and auditability suffer. An incorrect ZIP code, omitted street type, missing address number, and misspelled street name have different implications for linkage quality and should not be treated as equivalent failures. If these differences are collapsed into a single returned coordinate and geocoding score, downstream analyses can treat unlike records as though they had the same evidentiary basis. This is especially important in health research, where address quality and geocoding certainty can affect record linkage, exposure assignment, neighborhood classification, and spatial surveillance (3,8).

These concerns extend beyond accuracy at a single point in time. Multisite studies, data coordinating centers, and longitudinal cohorts must often rerun address workflows as records are updated, reference data change, and analytic definitions evolve. A reproducible workflow should therefore preserve enough intermediate information to explain why an address matched or failed and to recreate the decision later. Without those intermediate details, a plausible final coordinate can conceal an irreproducible linkage decision.

Privacy-sensitive workflows add a further design consideration: the ability to execute locally. Residential addresses linked to health records constitute protected health information, and transmitting them to external services can create governance, privacy, and reproducibility concerns (9). Local systems such as DeGAUSS (Decentralized Geomarker Assessment for Multi-Site Studies) demonstrate the value of decentralized geocoding and geomarker assessment in health research (10). However, transparent infrastructure is also needed upstream of geocoding: structured address components, reusable reference indexes, interpretable partial matches, deterministic joins to reference data, and audit fields that can be retained in analytic files. These capabilities are especially important in geomarker workflows, where small differences in address matching can change environmental exposure assignment (2,3,11).

The informatics task therefore extends beyond coordinate generation. Raw address strings are poor computational units for reproducible health data linkage. They collapse several semantic fields into one opaque value, impeding comparison, repair, review, and explanation of linkage decisions. A more auditable workflow should structure address components before matching or geocoding, preserve the evidence supporting each decision, and avoid low-resolution fallback coordinates when address-level evidence is absent. addr was developed to make this intermediate layer explicit by treating addresses as structured data rather than opaque text. The framework represents U.S. numbered thoroughfare addresses as typed components aligned with the Federal Geographic Data Committee address standard (12). Its scope is deliberately narrower than the general standard: the residential address forms most common in health research, with address-number, street, and place components separated before linkage. A single structured representation then supports review, staged matching, deterministic linkage, candidate expansion, and local geocoding. The structured record persists throughout the workflow rather than disappearing once a coordinate is generated. Investigators can therefore inspect component quality, identify the stage at which matching failed, and route a record to geocoding, candidate review, or manual remediation (13). In this manuscript, we describe addr as reusable address-data infrastructure for biomedical informatics (14). The central contribution is not another opaque geocoding endpoint. addr provides a structured intermediate address layer that makes parsing, matching, and geocoding decisions explicit, auditable, and reproducible. We describe the data model, staged matching framework, local geocoding workflow, and reference-data architecture, and evaluate geocoding completion, census-tract and block-group agreement among dual matches, coordinate separation, and processing time in applied benchmarks.

### Related Work

Existing geocoding systems cover overlapping but distinct functions. DeGAUSS packages local, containerized geocoding and geomarker assessment so that sensitive addresses remain within the analytic environment (10). Hosted ArcGIS and Google services accept address queries and return coordinates together with normalized address information and match or location metadata (15,16). These systems provide mature coordinate-generation workflows, but their outputs and internal matching decisions differ by service, locator, reference data, and request settings.

addr addresses a different layer of the workflow. It persists typed address components before coordinate generation, exposes ZIP-, street-, and address-number-stage evidence, retains partial matches without promoting them to higher-resolution results, and reuses the same structured representation for address-point linkage and local street-range geocoding. This design complements rather than replaces existing geocoders: external systems can remain comparators or downstream services while addr supplies an auditable intermediate record for validation, remediation, and sensitivity analysis.

## Materials and Methods

### Overview

addr is an open-source framework for transforming noisy U.S. address strings into structured address records that can be matched, linked, and geocoded. It is designed for health research settings in which investigators need local control over sensitive address data and a transparent audit trail of address-processing decisions. The framework is intended to support privacy-aware geomarker assessment workflows through multiple entry points, including an R package, containerized command-line or service workflows, and browser-based tools.

The current scope is U.S. numbered thoroughfare addresses, including common residential street addresses with an address number, street, place, state, and ZIP code. The framework is not a universal international address model, a postal-delivery certification system, or a United States Postal Service validator. Its purpose is to support health research workflows that need structured, reproducible linkage variables before spatial analysis.

### 2.2 Address data model

The structured address record contains three component groups: address number, street, and place (Figure 1). The address-number group includes an address-number prefix, digits, and suffix. The street group includes predirectional, street name, street type, and postdirectional fields. The place group includes place name, state, and ZIP code. This model preserves distinctions that raw strings obscure. A missing address number is different from a malformed address number; a missing street type is different from a conflicting street type; a ZIP-code variant is different from an exact ZIP-code match. These distinctions matter because they determine how much evidence supports a match and whether a result should be treated as address-level, street-level, ZIP-level, or unresolved.

**Figure 1:**
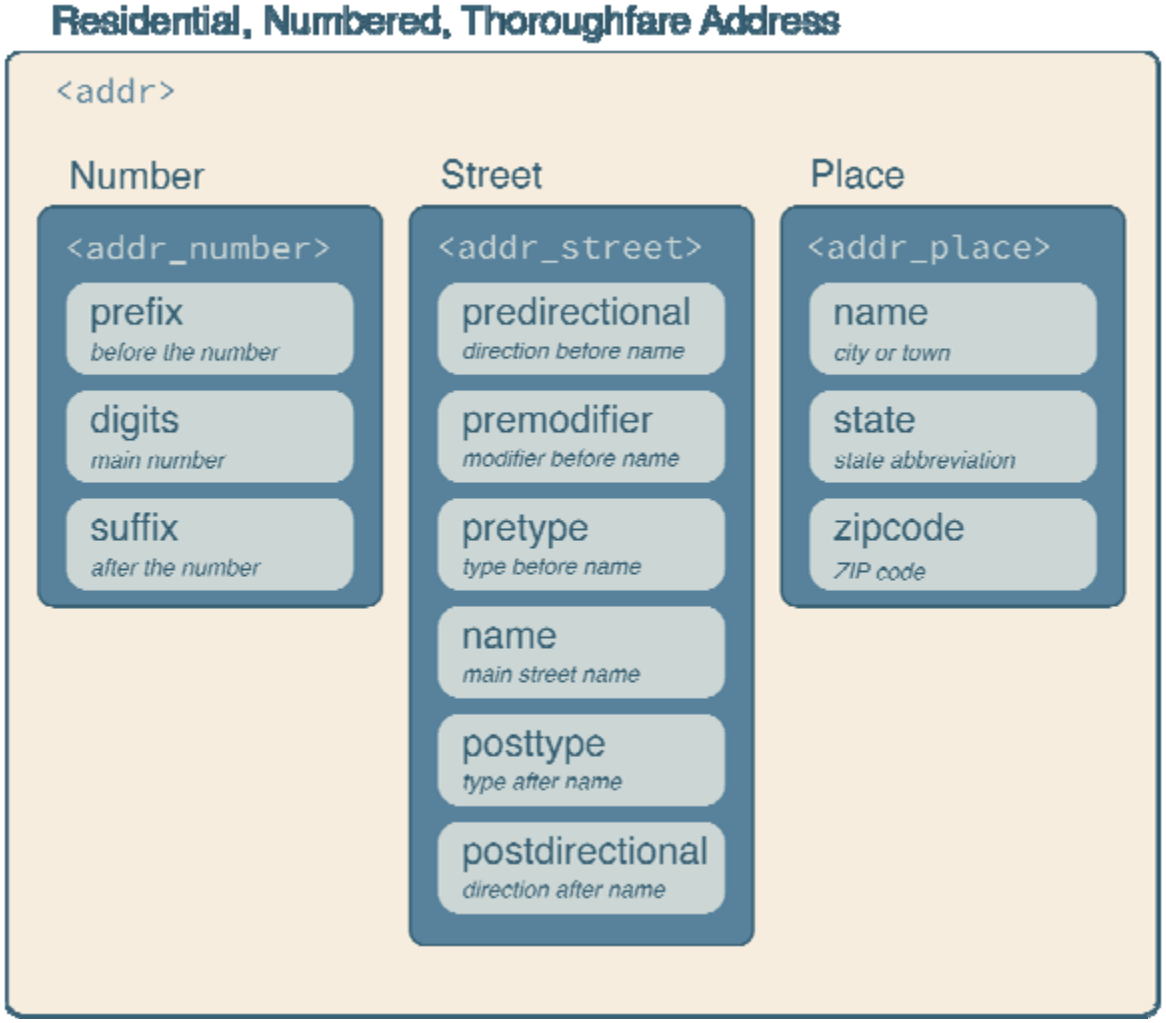
The structure of an address record (addr) and its three component groups.

The model also supports standardized rendering back to text. Thus, the same address can remain human-readable while also becoming a structured record for matching, review, and audit. The record is intentionally simple. It does not attempt to represent every possible address class or local addressing rule. Instead, it defines a practical intermediate form for the residential numbered thoroughfare addresses commonly encountered in U.S.-based health research. This allows the framework to expose the components most often needed for linkage while keeping the data model understandable to nontechnical reviewers.

### Parsing and normalization

Raw address strings are cleaned to reduce nuisance variation such as excess whitespace, inconsistent punctuation, and other common formatting differences. The cleaned string is parsed into candidate components, including address number, street name, directional fields, street type, place name, state, ZIP code, and subaddress information when present (Figure 1). addr 2.0.0 uses the usaddress Rust crate (version 0.1.0; https://github.com/boydjohnson/usaddress-rs), which tokenizes the address, derives token-level features, and applies a bundled conditional random field (CRF) model to label components. The upstream usaddress project trains its CRF model on labeled address sequences using Parserator (https://github.com/datamade/usaddress). Parsed components are normalized into the structured address record. Street types and directional fields are standardized where possible. ZIP codes are checked for valid five-digit form. Address-number digits are checked for numeric validity. The original input is retained so that reviewers can compare the raw string with the cleaned and structured interpretation. Parsing creates a structured representation for review, matching, and geocoding; it is not postal validation. Malformed or missing components are represented explicitly rather than silently coerced into valid-looking values. Normalization is also separated from matching. A normalized street type, directional value, or ZIP code can improve comparison, but normalization alone does not establish that the address exists in a reference source. This separation helps analysts distinguish component cleanup from evidence of a successful link.

### Staged address matching

Address matching proceeds in the order of ZIP code, street, then address number. ZIP code is evaluated first because it reduces the computational search space. Street comparison is then applied within the ZIP-defined candidate set. Address-number matching occurs only after ZIP and street evidence have been evaluated. This order produces interpretable failure stages. A record can fail before any ZIP match, match a ZIP but no street, match a street but no address number, or match through the address-number stage. The match-stage categories are none, ZIP, street, and number. These labels can be carried into quality reports, validation studies, and sensitivity analyses.

Street matching may use exact comparison, ZIP variants, typographic distance, phonetic or fuzzy street matching, geographic proximity, ordinal handling, street-type compatibility, and directional logic. These mechanisms are used to recover plausible matches across elements while preserving the stage at which evidence was found. For example, if no address-number match is found after street matching, the result remains a street-level match rather than being promoted to address-level evidence.

The staged design also supports transparent failure review. A ZIP-only match can suggest incomplete street information, an obsolete street name, or a boundary issue in the reference data. A street-level match without a number match can suggest an out-of-range address number, a missing address point, or a multi-unit building not represented at the desired specificity. These distinctions are useful both for manual review and for reporting data quality.

### Deterministic linkage and candidate review

The framework supports two output modes. In deterministic production workflows, each input address returns one selected reference match when a candidate is available. When multiple candidates remain after staged matching, deterministic tie-breaking is applied so that the same inputs, reference data, and parameters produce the same output. Deterministic tie-breaking supports reproducibility but is not a probabilistic uncertainty model. It should be interpreted as a reproducible selection rule, not as evidence that one candidate is statistically more likely than another.

In candidate-review workflows, plausible candidates can be retained for clerical review, quality control, or validation. Candidate expansion is useful for ambiguous addresses, duplicated reference records, multi-unit buildings, and streets with similar names inside the same ZIP code. These modes serve different analytic needs. Production linkage favors stable one-row-per-address outputs, whereas review workflows favor transparency about competing candidates.

Both modes use the same structured components and staged evidence so that reviewers can move between operational linkage and detailed quality assessment without changing the conceptual model.

### Reference address data

addr can link structured input records to address-point reference data, including the U.S. Department of Transportation National Address Database (NAD) (17). Address-point sources may include coordinates and metadata such as address identifiers, update dates, placement type, parcel identifiers, address class, and address type. Address-point placement varies across jurisdictions. Some points may represent rooftops, parcel centroids, building entrances, driveway locations, or other locally defined placements (18,19). For this reason, address-point matches are treated as source-specific reference-data matches, not as a uniform rooftop gold standard (Figure 2).

**Figure 2.**
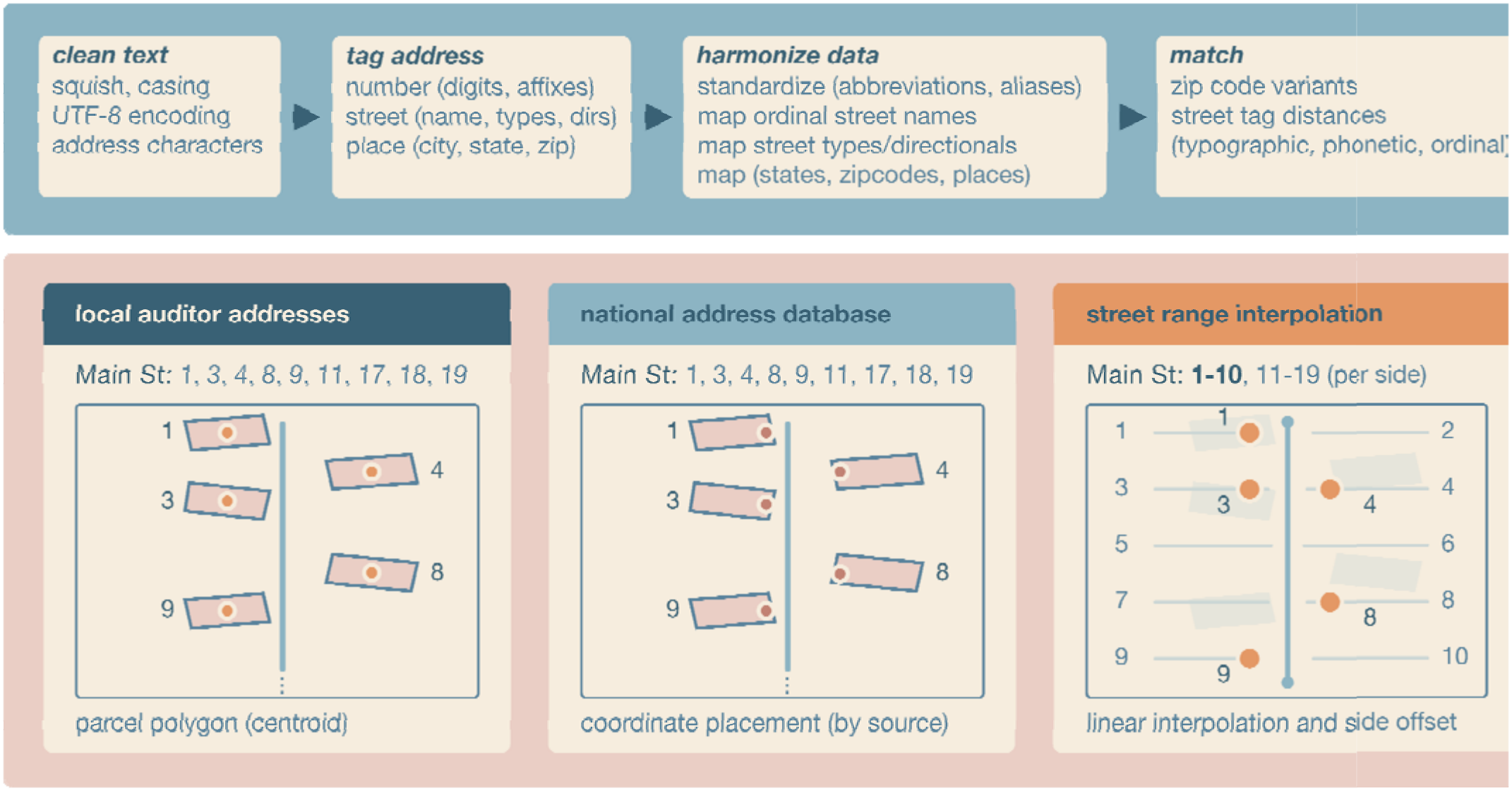
Geocoding and address matching both clean text, tag address components, harmonize them back to standards, and match components to reference data using different distances. Exact geocoded coordinates differ based on the point placement method and the reference data.

### Local geocoding with address ranges

When address-point matching to a reference dataset like the NAD is unavailable or not used, local geocoding can use U.S. Census Bureau TIGER (Topologically Integrated Geographic Encoding and Referencing) Line address-range features (20). The geocoder identifies candidate street segments, selects a range by address number, uses parity to infer side of street, interpolates along the segment, and offsets the point from the street centerline (Figure 2). This address-range workflow provides transparent, local coordinate generation from open reference data, but it is not rooftop geocoding. The returned coordinate reflects interpolation along a street segment and depends on the quality of the underlying range attributes and geometry.

If the ZIP code, street, or address range cannot be matched, the output geography remains missing. The framework does not substitute ZIP-code, city, or county centroids for failed address-level geocodes. This conservative missingness principle avoids false precision and lets analysts distinguish geocoding failure from successful address-range interpolation.

### Local data storage and reproducibility

Reference data are stored locally after installation or preparation so that prepared reference indexes can be reused across repeated matching workflows. Address-range data are partitioned so that geocoding reads only the files needed for relevant geographic areas. Reference data is installed as needed by county, but can also be installed in batch for the entire country ahead of time. Reproducible analyses should record software version, reference-data vintage, preparation date, local data source, and matching parameters. Deterministic outputs allow the same inputs, reference data, and parameters to produce the same linkage results. When ambiguity remains, the workflow preserves that ambiguity through stage labels or candidate-review outputs. Local storage also supports privacy-preserving execution because sensitive input addresses do not need to leave the analytic environment. The prepared reference data can be shared as workflow metadata even when the protected input addresses themselves cannot be shared.

### Comparator geocoders

Validation studies compare addr with reference standard coordinates and a comparator range-based geocoder. Parcel centroid coordinates obtained from Regrid, a commercial parcel database that aggregates and standardizes parcel records, in June 2025 are used as reference coordinates to evaluate positional accuracy of geocoding methods (21). DeGAUSS is used as the comparator geocoder, and is treated as a comparator rather than ground truth because it uses different parsing rules, reference data, scoring methods, candidate-ranking logic, and fallback behavior (10).

### Benchmarking: accuracy

To evaluate the accuracy of geocoded locations, we compared geocoded residential parcel addresses from Regrid in eight counties in the Cincinnati, Ohio, region (Hamilton, Butler, Clermont, and Warren in Ohio; Campbell, Kenton, and Boone in Kentucky, and Dearborn in Indiana). We used both addr and DeGAUSS, then compared the coordinates to the coordinates provided by Regrid, which we used as reference coordinates rather than error-free ground truth. Regrid is a commercial parcel and address database that provides standardized residential and property-level location information obtained from authoritative local government sources such as county assessor offices, local GIS departments, state agencies, and municipalities. Coordinates for each Regrid address represent the parcel centroid, which differs from street range geocoding performed by both addr and DeGAUSS (Figure 2).

We compared the level of precision achieved by addr and DeGAUSS. For addresses that were geocoded with range or range variant precision, coordinates from addr, DeGAUSS, and Regrid were transformed to s2 and matched to census tract and census block group 2020 geographies. We calculated the census geography agreement and distance between coordinates from each method. To assess differences in geocoding accuracy by type of home and urbanicity, we looked at agreement and distance between points by Regrid zoning subtype (single family, two family, multifamily) and by county.

### Benchmarking: agreement

To compare the performance of addr and DeGAUSS geocoding on messy, real-world addresses, we used a sample of addresses from the Cincinnati Children’s Hospital Medical Center (CCHMC) electronic health record (EHR). Use of these data was reviewed and classified as exempt from ongoing review by the CCHMC Institutional Review Board. The sample consisted of residential addresses of mental and behavioral health patients from January 1^st^, 2009, through September 1^st^, 2026. We geocoded each address using DeGAUSS and addr with each of the four preset settings. We compared the geocoding precision, census tract and block group agreement, and distance between points for four addr methods to DeGAUSS. The addr presets include: default; strict, which restricted matching to the input ZIP and set phonetic and fuzzy street-name distances to zero; exact-zip, which restricted matching to the input ZIP with default street matching; and loose, which used fuzzy street-name distance three and ignored street type and directionals

### Benchmarking: resource utilization

We used the same sample of EHR addresses to benchmark containerized addr 2.0.0 (2025 TAF, schema v2) and DeGAUSS geocoder 3.4.2 (bundled 2021 TIGER database) on the Cincinnati Children’s Research High Performance Cluster using Apptainer and IBM LSF. Identical CSV inputs contained 10,000 Cincinnati-region records (10,000 distinct address strings) or 100,000 broadly distributed records (87,409 distinct strings). DeGAUSS used released defaults (score threshold 0.5), and we evaluated the four addr presets (default; strict; exact-zip; loose). Each configuration was evaluated at 1, 4, and 16 allocated cores with three repeats per combination (90 measurements) and method order randomized within each original job. GNU time measured elapsed wall-clock time, including container startup and input/output, and maximum resident set size (RSS); image preparation and cleanup were excluded. RSS does not represent aggregate simultaneous worker memory, and filesystem caches were not flushed. Results are reported as medians of three successful runs.

### Artificial intelligence use

ChatGPT and Microsoft Copilot were used to generate R code for Figure 3 and assist with editing of the manuscript text. We reviewed all AI-generated text and code and take full responsibility for the content of the manuscript.

**Figure 3.**
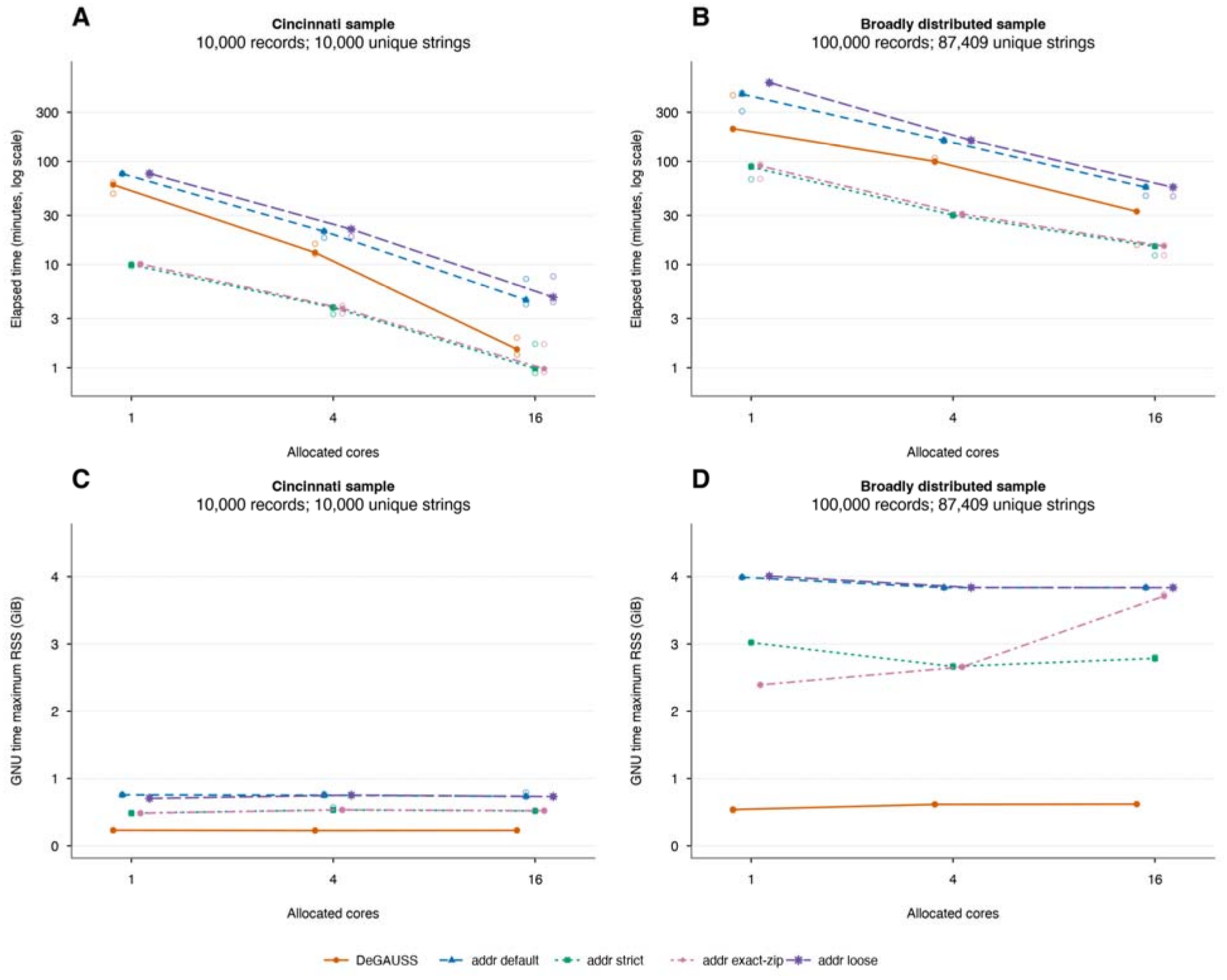
Computational performance of addr and DeGAUSS. Panels A and B show elapsed time on a logarithmic scale; panels C and D show GNU time maximum RSS on a linear scale. Open circles represent individual measurements, and colored symbols and lines show medians of three repeats per input–core–configuration combination. Horizontal offsets distinguish configurations at each core count. RSS is not aggregate simultaneous worker memory.

## Results

### Structured address representation

The structured representation preserves a human-readable address while exposing the components needed for computation. Address-number, street, and place fields can be inspected directly rather than remaining embedded in an opaque string. These fields can be compared with reference data, used to generate candidate matches, and retained as audit variables. During linkage, the structure distinguishes an address-number match from a street-only or ZIP-only match rather than collapsing these outcomes into a single success indicator. Table 1 displays synthetic records; the second record intentionally varies punctuation and capitalization while resolving to the same normalized components as the first.

**Table 1.**
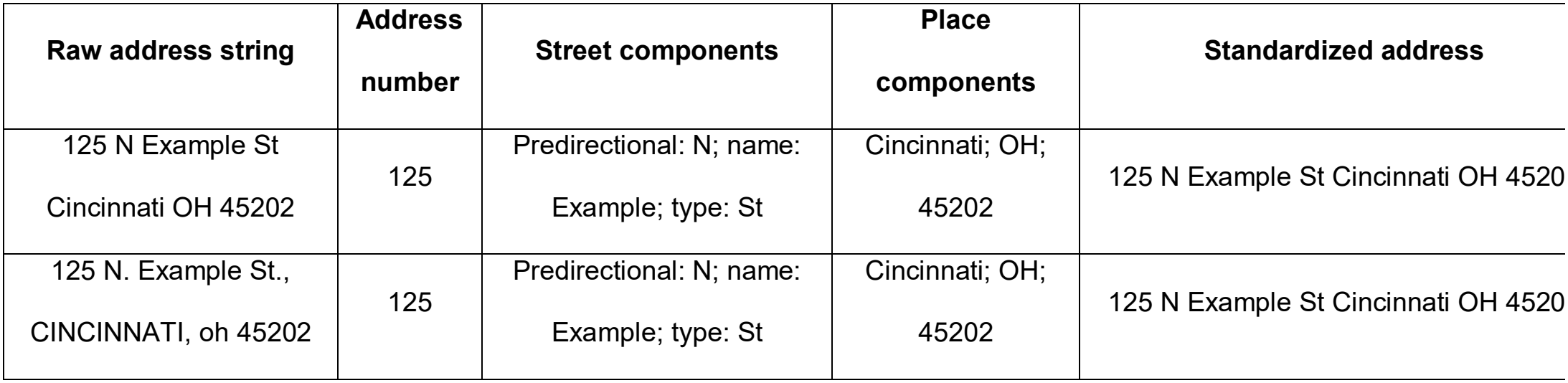
Synthetic examples of raw address variation and normalized structured components.

| **Raw address string** | **Address number** | **Street components** | **Place components** | **Standardized address** |
|---|---|---|---|---|
| 125 N Example St Cincinnati OH 45202 | 125 | Predirectional: N; name: Example; type: St | Cincinnati; OH; 45202 | 125 N Example St Cincinnati OH 4520[illegible] |
| 125 N. Example St., CINCINNATI, oh 45202 | 125 | Predirectional: N; name: Example; type: St | Cincinnati; OH; 45202 | 125 N Example St Cincinnati OH 4520[illegible] |

### Software tool

The addr package for R (currently v2.0.0) is available through R-universe (https://geomarker-io.r-universe.dev/addr). It is under review at CRAN and is developed openly online at https://github.com/geomarker-io/addr (14).

### Benchmarking: accuracy

The Regrid dataset consisted of 439,541 unique residential parcel addresses with non-missing coordinates. 93.7% of addresses were geocoded with range or range variant precision by addr, compared to 96.0% by DeGAUSS (Table 2). 406,423 addresses were geocoded with range or range variant precision by both addr and DeGAUSS. Overall, addr had higher tract agreement (99.4% vs 98.9%), higher block group agreement (99.1% vs. 97.8%), and smaller distance (median 44 m vs. 47 m) from Regrid coordinates compared to DeGAUSS (Table 3). These trends persisted across zoning subtypes, with the exception of DeGAUSS having slightly higher tract agreement for two family homes compared to addr (99.1% vs. 99.0%). addr had the highest agreement with Regrid for single family homes, while DeGAUSS tract agreement was highest for two family homes but block group agreement highest for single family homes (Table 3). Across eight counties, median distance from Regrid was consistently smaller for addr (40–67 m) than for DeGAUSS (44–70 m), while census-tract and block-group agreement varied by county (Table 4). Agreement and distance generally did not vary with population density or number of addresses per county.

**Table 2:** Geocoding stage among all Regrid addresses (n = 439,541); reported as n (%).

| **Geocode stage** | **addr** | **DeGAUSS** |
|---|---|---|
| none | 14,836 (3.4%) | 2,498 (0.6%) |
| street | 7,632 (1.7%) | 10,008 (2.3%) |
| street variant | 5,059 (1.2%) | 5,112 (1.2%) |
| range | 407,301 (92.7%) | 419,063 (95.3%) |
| range variant | 4,713 (1.1%) | 2,860 (0.7%) |

**Table 3.** Agreement with and distance from Regrid, overall and by zoning subtype; addresses classified as range or range variant by both geocoders; agreement reported as n (%); distance reported as median (Q1, Q3) meters; zoning subtype was obtained from Regrid.

| **Measure** | **Geocoder** | **Overall** | **Single family** | **Two family** | **Multi family** |
|---|---|---|---|---|---|
| Addresses, N |  | 406,423 | 345,679 | 21,545 | 39,199 |
| Census tract agreement | addr | 404,107 (99.4%) | 343,930 (99.5%) | 21,326 (99.0%) | 38,851 (99.1%) |
|  | DeGAUSS | 402,042 (98.9%) | 342,076 (99.0%) | 21,345 (99.1%) | 38,621 (98.5%) |
| Census block group agreement | addr | 402,659 (99.1%) | 342,777 (99.2%) | 21,245 (98.6%) | 38,637 (98.6%) |
|  | DeGAUSS | 397,684 (97.8%) | 338,515 (97.9%) | 21,064 (97.8%) | 38,105 (97.2%) |
| Distance from Regrid (m) | addr | 44 (27, 75) | 43 (27, 75) | 43 (26, 72) | 46 (27, 77) |
|  | DeGAUSS | 47 (31, 79) | 47 (31, 79) | 46 (30, 74) | 48 (31, 79) |

**Table 4.** Agreement with and distance from Regrid by county among addresses geocoded with range or range variant precision by both methods; agreement is reported as n (%) and distance as median (Q1, Q3) meters. Population density is the 2020 decennial Census population divided by 2020 Census county land area in km², excluding water (U.S. Census Bureau, 2020 Census and TIGER/Line county land areas).

| **Measure** | **Geocoder** | **Hamilton, OH** | **Kenton, KY** | **Butler, OH** | **Campbell, KY** | **Warren, OH** | **Boone, KY** | **Clermont, OH** | **Dearborn, IN** |
|---|---|---|---|---|---|---|---|---|---|
| Addresses, N |  | 221,285 | 16,267 | 72,397 | 13,651 | 20,177 | 22,504 | 39,158 | 984 |
| Population per km² (2020) |  | 791.1 | 407.2 | 323.1 | 237.5 | 233.1 | 213.2 | 178.0 | 64.1 |
| Census tract agreement | addr | 220,115 (99.5%) | 16,111 (99.0%) | 72,142 (99.6%) | 13,534 (99.1%) | 19,971 (99.0%) | 22,449 (99.8%) | 38,802 (99.1%) | 983 (99.9%) |
|  | DeGAUSS | 218,541 (98.8%) | 16,093 (98.9%) | 71,846 (99.2%) | 13,557 (99.3%) | 20,012 (99.2%) | 22,351 (99.3%) | 38,659 (98.7%) | 983 (99.9%) |
| Census block group agreement | addr | 219,349 (99.1%) | 16,068 (98.8%) | 71,870 (99.3%) | 13,513 (99.0%) | 19,943 (98.9%) | 22,393 (99.5%) | 38,545 (98.4%) | 978 (99.4%) |
|  | DeGAUSS | 216,027 (97.6%) | 15,890 (97.7%) | 71,171 (98.3%) | 13,458 (98.6%) | 19,923 (98.7%) | 22,173 (98.5%) | 38,089 (97.3%) | 953 (96.8%) |
| Distance from Regrid (m) | addr | 40 (25, 68) | 53 (29, 93) | 44 (29, 72) | 48 (28, 78) | 42 (27, 73) | 46 (26, 83) | 67 (36, 126) | 55 (31, 100) |
|  | DeGAUSS | 44 (29, 72) | 55 (33, 95) | 46 (32, 74) | 50 (31, 80) | 46 (30, 76) | 49 (30, 86) | 70 (40, 128) | 57 (34, 101) |

### Benchmarking: agreement

There were 1,023,905 residential addresses, excluding 17,653 flagged institutional addresses, recorded for Cincinnati Children’s mental and behavioral health patients seen between 2009 and 2026. Address standardization and deduplication resulted in 575,822 unique addresses. DeGAUSS geocoded the greatest number of addresses with range precision (Table 5). For the addr methods, the preset with the least geocoding restrictions (addr_loose) geocoded the most addresses with range precision.

**Table 5.** Geocoding stage for EHR address records by configuration; values are n (%).

| **geocode_stage** | **addr_strict** | **addr_exact-zip** | **addr_default** | **addr_loose** | **degauss** |
|---|---|---|---|---|---|
| range | 843,819 (82%) | 858,206 (84%) | 858,206 (84%) | 888,274 (87%) | 905,194 (88%) |
| range_variant | 0 (0%) | 0 (0%) | 16,999 (1.7%) | 25,832 (2.5%) | 16,568 (1.6%) |
| street | 32,050 (3.1%) | 33,564 (3.3%) | 30,305 (3.0%) | 74,989 (7.3%) | 41,941 (4.1%) |
| street_variant | 0 (0%) | 0 (0%) | 18,686 (1.8%) | 13,206 (1.3%) | 9,743 (1.0%) |
| none | 148,036 (14%) | 132,135 (13%) | 99,709 (9.7%) | 21,604 (2.1%) | 50,459 (4.9%) |

80.9% to 85.2% of addresses were geocoded with range or range variant precision by both DeGAUSS and addr depending on the selected addr preset. All addr methods had high tract (96.8% to 98.9%) and block group (95.4% to 97.9%) agreement with DeGAUSS, with the strictest preset having the highest agreement, and the most relaxed preset having the lowest agreement (Table 6). The distribution of distance between addr and DeGAUSS geocoded points was consistent across addr methods.

**Table 6.** Census-tract and block-group agreement with DeGAUSS and distance between geocoded points, restricted to records geocoded with range or range variant precision by both methods; agreement is n (%) and distance is median (Q1, Q3) meters.

|  | **addr_strict**<br>N = 828,332 (80.9%) | **addr_exact-zip**<br>N = 833,434 (81.4%) | **addr_default**<br>N = 845,323 (82.6%) | **addr_loose**<br>N = 872,477 (85.2%) |
|---|---|---|---|---|
| Tract agreement | 818,911 (98.9%) | 823,118 (98.8%) | 832,515 (98.5%) | 844,499 (96.8%) |
| Block group agreement | 811,168 (97.9%) | 815,121 (97.8%) | 824,411 (97.5%) | 832,628 (95.4%) |
| Distance (m) | 5 (3, 10) | 5 (3, 10) | 5 (3, 10) | 5 (3, 12) |

### Benchmarking: resource utilization

Overall, addr strict and exact-zip were fastest, followed by DeGAUSS and then addr default and loose, with this ranking maintained across both samples and all core counts and runtimes decreasing as allocated cores increased. Figure 3 shows that restricting addr matching to the input ZIP substantially reduced computation time: strict and exact-zip had the shortest median runtimes in every input–core combination, with little difference between them. For 100,000 records at 16 cores, both completed in approximately 15 minutes, compared with 33 minutes for DeGAUSS and 56 minutes for addr default and loose. Thus, these restricted presets were approximately twice as fast as DeGAUSS and nearly four times as fast as addr default under these conditions. Runtime decreased with additional allocated cores for all configurations, whereas reported maximum RSS changed comparatively little with core count for most configurations and was consistently lower for DeGAUSS. The larger input increased both runtime and reported RSS. From 4 to 16 cores, addr runtimes decreased more for the Cincinnati area sample (3.9–4.6-fold) than for the broad sample (2.0–2.8-fold), suggesting workload-dependent scaling that may reflect the influence of geographic group sizes on addr’s ZIP-group scheduling, unlike DeGAUSS’s per-address tasks, although sample size and CPU differences prevent isolating this mechanism. These findings indicate a computational advantage for the ZIP-restricted presets, to be weighed against their accuracy and precision; heterogeneous CPUs limit conclusions about parallel scaling, and reported RSS does not represent aggregate worker memory.

## Discussion

### Principal findings

The findings support three main conclusions. First, addr TIGER/Line geocoding can closely reproduce the geographic assignments produced by an existing DeGAUSS street-range workflow: among addresses geocoded by both systems, census-tract and block-group agreement was high (>97%) and median coordinate separation was modest. Second, tuning matching criteria changed both geocoding completion and agreement: loose settings returned more range-level addr matches, whereas strict settings had the highest geographic agreement with DeGAUSS among shared matches. Third, across the Cincinnati and broadly distributed samples of clinical addresses, addr’s strict and exact-zip presets were faster than DeGAUSS, whereas its default and loose presets were slower, with all configurations benefiting from additional cores and DeGAUSS consistently showing lower reported maximum RSS. High agreement in final geography should not be interpreted as equivalence between the two workflows. Two geocoders can assign the same tract while relying on different address evidence, and they can return nearby coordinates while differing in how they handled a ZIP-code variant, street-name discrepancy, or missing address number. addr retains these intermediate decisions as data. This makes the output more useful for informatics workflows than a coordinate alone because investigators can audit why a record did or did not match, define the minimum acceptable match stage for an analysis, and repeat the analysis under alternative criteria.

Previously published parcel-linkage results reinforce this interpretation. Exact agreement for fuzzy address-component matching in previous work (11), together with lower agreement for coordinate-based linkage, suggests that preserving and comparing address semantics can add information beyond spatial proximity alone. These results are dataset-specific and do not establish universal superiority, but they provide convergent evidence that structured component matching is a valuable part of an address-to-exposure pipeline.

### Informatics contribution

The principal informatics contribution of addr is a reusable intermediate data layer between raw address strings and downstream spatial linkage. In many workflows, this layer is implicit: an address is sent to a geocoder and replaced by a coordinate, leaving little structured evidence about parsing, normalization, candidate generation, or failure. addr instead represents address-number, street, and place components as typed objects that remain available throughout matching and geocoding. The resulting data can be inspected with ordinary R tools, joined to analytic records, summarized in quality reports, and retained as provenance.

This representation provides fine-grained control over the evidence required for a link. Investigators can distinguish exact ZIP-code agreement from a prespecified ZIP variant, evaluate street-name similarity separately from street-type and directional compatibility, require address-number evidence when address-level specificity is essential, and retain plausible candidates for review rather than collapsing them into a single opaque score. Because these decisions are recorded as variables, matching criteria can be prespecified, audited, and varied in sensitivity analyses.

The R-native interface is operationally important. addr can be invoked directly within the same R pipeline used for cohort construction, quality control, exposure assignment, and statistical analysis. This avoids repeated handoffs between an analytic script and an external geocoding service, reduces the code needed to reconcile returned fields, and makes the complete workflow easier to rerun. Local execution also allows protected addresses to remain within the governed analytic environment while prepared reference data and reproducible software specifications are shared across sites.

### Relationship to existing systems

addr is complementary to, rather than a replacement for, existing geocoding systems. DeGAUSS established an important model for decentralized geocoding and geomarker assessment, particularly when sensitive addresses should not be transmitted to an external service (10). ArcGIS and Google provide mature hosted geocoding services supported by proprietary reference data and service-specific matching logic (15,16). addr addresses a different point in the workflow: it exposes a structured and auditable address record, makes staged matching criteria explicit, and supports local TIGER/Line geocoding directly from R. The comparison with DeGAUSS is therefore informative for both agreement and complementarity. High tract and block-group agreement indicates that addr can reproduce established street-range geocoding results for most shared matches. Cases resolved only by addr demonstrate differences in matching behavior, but do not by themselves establish improved completeness or accuracy. Validation of these discordant matches against independent address-level evidence is needed to distinguish true recovery from permissive matching.

### Implications for health research

Address processing is an analytic measurement step, not merely a preprocessing task. A failed or overly permissive match can change cohort linkage, neighborhood classification, environmental exposure assignment, spatial surveillance, and the estimated association between place and health (2,3). The appropriate matching threshold also depends on the scientific question and the spatial characteristics (specificity, variation, gradient, etc.) of the exposure of interest. For example, parcel-level housing code violations can be linked to individual residential addresses to study pediatric asthma, and health risk assessment can be performed at the address level (22,23). These applications may require address-number or parcel-level evidence to ensure that exposures are assigned accurately. For area-level measures, such as census-tract characteristics, analysts should evaluate whether positional uncertainty changes geographic assignment or exposure classification (3,8). addr makes these choices visible instead of embedding them in an undocumented service decision.

Explicit match stages also support principled missingness. When address-level evidence is absent, retaining a street-level result or a missing coordinate is often preferable to silently substituting a ZIP-code or municipal centroid (3,8). Analysts can then report completion by match stage, compare included and unresolved records, and evaluate how alternative acceptance criteria affect sample composition and effect estimates. This is especially important in biomedical datasets because address quality may vary with mobility, housing instability, rurality, institutional residence, and the age or source of the record.

Computational performance affects the feasibility of repeated address-history processing and sensitivity analyses. The resource-utilization benchmark showed a preset-dependent advantage: for 100,000 records at 16 cores, strict and exact-zip required approximately 15 minutes, compared with 33 minutes for DeGAUSS and 56 minutes for addr default and loose. Together with the greater geocoding completion of loose settings but higher comparator agreement of strict settings, these results support selecting matching criteria according to the required coverage, spatial evidence, and computational budget.

### Limitations

The computational comparisons should be interpreted as observed HPC performance, because CPU models differed across jobs. The Cincinnati and broad samples differed in size, geographic distribution, and duplication, so their different scaling patterns cannot isolate the effect of addr’s ZIP-group scheduling versus DeGAUSS’s per-address tasks. GNU time maximum RSS was lower for DeGAUSS but does not measure aggregate simultaneous memory across workers and should not be used to infer total job RAM requirements.

The scope of addr is intentionally limited to U.S. numbered thoroughfare addresses. Current handling of subaddresses and multi-unit buildings, a known challenge within geocoding workflows (13,18), requires further development. TIGER/Line coordinates are interpolated along street ranges rather than observed rooftop locations, and address-point placement can vary across jurisdictions. Differences in reference-data coverage and vintage may therefore explain some discordance independently of the matching algorithm.

Deterministic tie-breaking provides reproducibility but not probabilistic uncertainty. Broader validation should examine different regions, address types, levels of input degradation, and population groups, with particular attention to whether unresolved or lower-stage matches are distributed unequally across settings relevant to health equity.

### Future work

Methodologic development should extend multi-unit and subaddress handling, support additional address classes such as rural routes, intersections, landmarks, and P.O. boxes, and add probabilistic candidate ranking while preserving the current auditable stage variables. A further priority is to connect geocoding uncertainty to downstream analyses by testing whether alternative match thresholds materially change exposure distributions, neighborhood assignments, or estimated health associations. Future work could also apply a similar framework to address formats in other countries.

Because addr runs within R, these extensions can be evaluated as part of complete, scripted analytic workflows rather than as isolated geocoding tests. Reproducible benchmark datasets, versioned reference-data manifests, and standardized quality reports would make it easier for investigators to compare settings, share methods without sharing protected addresses, and document the evidentiary basis of each spatial link.

## Conclusions

addr provides address-data infrastructure for biomedical research by treating an address as a structured, inspectable record rather than an opaque string submitted to a geocoding endpoint. Typed components, staged matching, explicit partial-match outputs, local reference data, and deterministic processing make the path from a raw address to a spatial link easier to audit and reproduce.

Evaluation indicates that addr TIGER/Line geocoding can closely reproduce DeGAUSS tract and block-group assignments while resolving some additional records through more flexible component matching. Its fine-grained control over matching criteria, direct integration with R, local execution, and promising computational efficiency are particularly relevant to informatics workflows that must balance scale, privacy, and explainability.

addr provides more than coordinate generation: it provides a transparent and reusable framework for deciding what constitutes an acceptable address link and for carrying that decision into exposure assessment and health-data analysis.

## Data Availability

Parcel addresses from Regrid were obtained via purchase of county-level standard parcel data at https://app.regrid.com/store in June 2025. The LOVELAND Technologies license agreement does not permit redistribution of the raw data, so we share them directly, although other researchers may purchase the same data. Patient addresses obtained from the Cincinnati Children's electronic health record are protected health information. They cannot be shared outside the research team per our Institutional Review Board. addr (v2.0.0) and DeGAUSS (v3.4.2) are open packages available from https://github.com/geomarker-io/addr and https://degauss.org/. All analytic code for the manuscript can be found at https://github.com/geomarker-io/addr_benchmark.

https://github.com/geomarker-io/addr_benchmark

https://app.regrid.com/store

## List of Abbreviations

DeGAUSS: Decentralized Geomarker Assessment for Multi-Site Studies
EHR: electronic health record
U.S.: United States
NAD: National Address Database
TIGER: Topologically Integrated Geographic Encoding and Referencing
CRF: conditional random field
m: meters
RSS: resident set size
CPU: central processing unit

## Declarations

### Ethics approval and consent to participate

Use of patient addresses from Cincinnati Children’s Hospital Medical Center (CCHMC) electronic health record was reviewed and classified as exempt from ongoing review by the CCHMC Institutional Review Board.

### Consent for publication

Not applicable

### Authors’ contributions

CSH contributed to the conception and design of the work and interpretation of data, and drafted the manuscript. ERM and CB developed the software, contributed to the conception and design of the work, and contributed to the acquisition, analysis, and interpretation of data. CB also contributed to drafting the primary manuscript, acquiring funding, and supervising the work. All authors read and approved the final version.

## Acknowledgements

Not applicable

